# Sex-specific association of body composition with left ventricular geometry and function parameters beyond body mass index: Results from the NAKO-MRI study

**DOI:** 10.64898/2026.11.30.26369280

**Authors:** Juliane Maushagen, Christopher Schuppert, Christopher L. Schlett, Tobias Haueise, Martyna Flis, Peter M. Full, Tobias Nonnenmacher, Robin Tibor Schirrmeister, Balázs Bogner, Matthias Jung, Hermann Brenner, Christoph M. Friedrich, Tafirenyika Gwenzi, Anna Köttgen, Lilian Krist, Marcello Ricardo Paulista Markus, Thoralf Niendorf, Annette Peters, Stefan N. Willich, Hans-Ulrich Kauczor, Elias Kellner, Tobias Norajitra, Marco Reisert, Jakob Weiß, Fabian Bamberg, Jeanette Schulz-Menger, Susanne Rospleszcz

**Affiliations:** Department of Diagnostic and Interventional Radiology, Medical Center and Faculty of Medicine - University of Freiburg, Freiburg, Germany; Institute for Clinical Diabetology, German Diabetes Center, Leibniz Center for Diabetes Research at Heinrich Heine University Düsseldorf, Düsseldorf, Germany; German Center for Diabetes Research (DZD), Neuherberg, Germany; Division of Medical Image Computing, German Cancer Research Center (DKFZ), Heidelberg, Germany; Medical Faculty Heidelberg, Heidelberg University, Heidelberg, Germany; Department of Diagnostic and Interventional Radiology, Heidelberg University Hospital, Heidelberg, Germany; Medical Physics, Department of Diagnostic and Interventional Radiology, Medical Center and Faculty of Medicine - University of Freiburg, Freiburg, Germany; Cancer Prevention Graduate School, German Cancer Research Center (DKFZ), Heidelberg, Germany; Department of Computer Science, University of Applied Sciences and Arts Dortmund, Germany; Institute for Medical Informatics, Biometry and Epidemiology (IMIBE), University Hospital Essen, Germany; Division of Clinical Epidemiology of Early Cancer Detection, German Cancer Research Center (DKFZ), Heidelberg, Germany; Clinic for Hematology and Oncology, University Hospital Schleswig-Holstein (UKSH), Lübeck, Germany; Institute of Epidemiology and Prevention, Medical Center and Faculty of Medicine - University of Freiburg, Freiburg, Germany; Institute of Social Medicine, Epidemiology and Health Economics, Charité-University Medical Center Berlin, Berlin, Germany; Department of Internal Medicine B, University Medicine Greifswald, Greifswald, Germany; German Centre for Cardiovascular Research (DZHK), partner site North, Greifswald, Germany; Berlin Ultrahhigh Field Facility (B.U.F.F.), Max Delbrueck Center for Molecular Medicine in the Helmholtz Association and Charité - Universitätsmedizin Berlin, corporate member of Freie Universität Berlin and Humboldt Universität zu Berlin, Berlin, Germany; Institute of Epidemiology, Helmholtz Zentrum München - German Research Center for Environmental Health (GmbH), Neuherberg, Germany; Chair of Epidemiology, IBE, LMU Medizin, Ludwig-Maximilians-Universität München, Germany; German Center for Diabetes Research (DZD e.V.), Neuherberg, Germany; DZHK (German Centre for Cardiovascular Research), partner site Munich Heart Alliance, Munich, Germany; Division of Medical Image Computing, German Cancer Research Center (DKFZ), Heidelberg, Germany; Translational Lung Research Center Heidelberg (TLRC), Member of the German Center for Lung Research (DZL), University of Heidelberg, Heidelberg, Germany; Department of Stereotactic and Functional Neurosurgery, Medical Center - University of Freiburg, Faculty of Medicine, University of Freiburg, Freiburg, Germany; Charité - Universitätsmedizin Berlin, corporate member of Freie Universität Berlin and Humboldt Universität zu Berlin, Berlin, Germany; Working Group on CMR, Experimental and Clinical Research Center, Max Delbrück Center for Molecular Medicine in the Helmholtz Association and Charité - Universitätsmedizin Berlin, Berlin, Germany; DZHK (German Centre for Cardiovascular Research), partner site Berlin, Berlin, Germany

**Author notes:** Corresponding author Dr. Susanne Rospleszcz, Hugstetter Str. 55, 79106 Freiburg, 0049 761 270-39350.

## Abstract

**Background:** Adipose tissue (AT) distribution, beyond body mass index (BMI), is increasingly recognized as a significant risk factor for unfavorable cardiac remodeling. While visceral AT (VAT) is well established as a key contributor to development and progression of cardiometabolic disorders, the role of other ectopic AT depots remains less clear. In particular, since men and women exhibit different body composition patterns, sex-specific characterization of AT distribution and its relation to cardiac phenotypes is crucial. We aim to use population-based magnetic resonance imaging (MRI) to investigate the association between AT distribution and left ventricular cardiac geometry and function.

**Methods:** Cross-sectional data from the MRI-subsample of the German National Cohort (NAKO) were analyzed. Exposures of interest were VAT, subcutaneous AT (SAT), as well fat in skeletal muscle (SMFF), liver, pancreas, lumbar vertebral bone marrow (BMAT), and kidney sinus. Outcomes of interest were left ventricular end-diastolic volume (EDV), end-systolic volume (ESV), stroke volume, ejection fraction, end-diastolic myocardial mass and concentricity index (mass/volume ratio, LVCI) normalized by height in m^1.7^, where appropriate. Associations were evaluated by confounder-adjusted sex-specific linear regression models with correction for multiple testing.

**Results:** After exclusion of individuals with prevalent cardiovascular disease or missing values, the final sample consisted of N=9,207 women (mean age 47.5±12.2 years, mean BMI 25.8±5.1 kg/m^2^, 29.5% hypertension, 3.6% diabetes) and N=11,891 men (mean age 46.6±12.2 years, BMI 26.8±4 kg/m^2^, 41.1% hypertension, 3.5% diabetes). VAT and hepatic fat showed stronger associations with LVCI in women (hepatic fat: β_women_ = 0.14, 95% CI [0.12; 0.17] vs. β_men_ = 0.13, 95% CI [0.11; 0.15]), while SAT showed stronger inverse association with LVCI in men (β_men_ = -0.09, 95% CI [-0.12; -0.06] vs. β_women_ = -0.05, 95% CI [-0.1; 0]). SMFF showed inverse associations with LVMM with larger estimates in men (β_men_ = -0.29, 95% CI [-0.31; -0.26] vs. β_women_ = -0.24, 95% CI [-0.26; -0.21]). For both sexes, higher values in any adipose tissue were associated with lower EDV, ESV, stroke volume or cardiac output.

**Conclusion:** Higher values in abdominal and ectopic adipose tissue tend to show unfavorable associations with cardiac function and structure, with varying effect sizes according to location and distribution of fat. Sex-specific differences in these findings highlight variations in underlying body composition and suggest distinct pathophysiological pathways, underscoring the need for further analysis.

## Introduction

Obesity has reached endemic proportions. It drives many diseases, such as cardiovascular disease (CVD), diabetes, or specific cancer types, thus representing a major public health challenge^1^. As these conditions develop, however, overall obesity as reflected by BMI appears to play a less important role than the distribution of distinct adipose tissues. For instance, visceral adipose tissue (VAT) is strongly associated with incident heart failure^2^, while the role of subcutaneous adipose tissue (SAT) is less clear with studies reporting modestly protective effects for cardiac events^3^ or adverse associations^4^. Moreover, hepatic fat is robustly associated with diabetes^5^ and skeletal myosteatosis is associated with major adverse cardiovascular events^6^. These associations underscore the heterogeneity of the role of adipose tissue distribution in cardiometabolic diseases. This heterogeneity furthermore differs by sex, which is for adipose tissue distribution generally reflected as higher VAT or hepatic fat in men and higher SAT in women^7^. Consequently, sex-differences in the association of adipose tissue and CVD are present as well^8^. Even though women show lower VAT on average, the association with cardiometabolic health appears stronger compared to men in the Framingham heart study^9^. In comparison, in the UK Biobank VAT and skeletal muscle fat fraction were associated with incident diabetes mellitus and major adverse cardiac events in both women and men, while decreases in muscle mass were associated with incident diseases in men only^10^.

Obesity-related CVD develops over a long period of time. To understand the development, it is crucial to evaluate the relation of adipose tissue and cardiac geometry and function before overt disease. In individuals without CVD, it was shown that increased VAT and hepatic fat were associated with declined left ventricular function and structure parameters independently of BMI and total body fat, while SAT showed no associations^11^. Additionally, in individuals from the UK Biobank, VAT was inversely related to cardiac function^12^. For other ectopic adipose tissues, such as skeletal muscle fat fraction, adverse effects on cardiac function are reported as well, however, the evidence is scarce particularly regarding sex-specific associations^13^. Potential mechanisms include the secretion of pro-inflammatory cytokines causing low grade systemic inflammation or lipotoxic effects that impair cardiomyocyte function. Mechanisms might differ between women and men and postmenopausal-related changes in adipose tissue distribution might coincide with unfavorable cardiometabolic risk pattern including adverse changes in cardiac geometry and function^14^.

Understanding the sex-specific associations of distinct adipose tissue depots with cardiac geometry and function is crucial for developing effective and well-targeted prevention strategies. Despite this importance, evidence remains scarce regarding how distinct adipose depots relate to cardiac geometry and function in population-based samples before the onset of overt CVD. Hence, the aim of this study was to evaluate sex-specific associations between a comprehensive panel of adipose tissue depots and eight MRI-based parameters of left ventricular geometry and function. Furthermore, we explored whether complete blood count inflammation markers mediate these sex-specific relations.

## Methods

### Study sample

The German National cohort study (NAKO) is a multicenter, prospective, ongoing, large population-based cohort study across Germany conducted in 18 study centers^15^. Recruitment took place between 2014-2019 and N>205,000 individuals, aged 19 to 74 years from both, rural and urban areas were enrolled. The baseline examination consisted of a comprehensive health assessment covering standardized face-to-face interviews, physical and medical examination, self-administered questionnaires and the collection of a wide range of biological samples^15^. A subset of N=30,868 individuals additionally underwent whole body MRI assessment after the baseline health examination (median time 15 days, interquartile range 35 days)^16^. In the current study, we used cross-sectional data from the baseline MRI subgroup. For the analysis we excluded individuals with low image quality, cancer, myocardial infarction, angina pectoris, heart failure, arrhythmia, peripheral artery disease, stroke, statistical outliers defined as values below or above 4 standard deviations from the mean or missing data. All relevant ethics committees approved the NAKO study and all participants gave written informed consent prior to the enrollment into the study.

### Adipose tissue exposures

Adipose tissue was quantified using whole-body MRI with identical 3.0-T MR systems (Magnetom Skyra; Siemens Healthcare, Erlangen, Germany) and uniform protocols at all MRI study sites^16^. Main exposures were visceral adipose tissue (VAT) measured in liter, subcutaneous abdominal adipose tissue (SAT) measured in liter, hepatic fat defined as proton-density fat fraction (PDFF) in percentage and skeletal muscle fat fraction (SMFF) in percentage. As additional exposures we assessed pancreas fat fraction in percentage, intramuscular adipose tissue (IMAT) measured in liter, kidney sinus fat in liter and bone marrow fat fraction (BMFF) in percentage in the lumbar vertebrae L1 and L2. VAT, SAT, SMFF, pancreas fat, IMAT, BMFF and kidney sinus fat were quantified with T_1_-weighted two-point VIBE Dixon sequence^16^ and hepatic fat was quantified with six-point Dixon sequence^17^. Details are given in the Supplementary Text.

### Cardiac geometry and function outcomes

As outcomes we used cardiac parameters, which include geometry and function of the left ventricle (LV). Cardiac parameters were obtained by acquiring a steady-state free precession full-cycle cine image stack in the short-axis view during the whole cardiac cycle, covering the heart from the apex to the base^18^. LV endocardial contours were delineated such that the papillary muscles were assigned to the ventricular blood pool rather than the myocardium, in accordance with clinical practice and current guideline recommendations^19^. In detail, the cardiac parameters comprised of end-diastolic volume (LVEDV), end-systolic volume (LVESV), stroke volume (LVSV), ejection fraction (LVEF), cardiac output (LVCO), wall thickness (LVWT), end-diastolic myocardial mass (LVMM) and the concentricity index defined as the ratio of LVMM to LVEDV^20^. For statistical analyses cardiac parameters were indexed to height^1.7 to account for body size where appropriate^21^.

### Complete blood count mediators

Blood markers based on complete blood count (CBC) were considered potential inflammatory mediators in exploratory mediation analyses. Included CBC markers were 1) white blood cells: leucocyte count with proportions of neutrophils, monocytes, lymphocytes, eosinophiles, basophiles and the ratio of neutrophil-to-lymphocytes; 2) red blood cells: Erythrocyte count, red cell distribution width, hematocrit, hemoglobin and mean corpuscular volume; 3) thrombocytes: thrombocyte count and mean platelet volume. CBC markers were measured in EDTA-plasma. White blood cells were quantified by fluorescence flow cytometry or impedance and VCS technology while red blood cell and platelet markers were measured by impedance or photometry. CBC markers were measured in a subset of individuals, resulting in analyses for CBC markers with sample sizes ranging from 2,757 to 20,986 individuals (Supplementary Table 1).

**Table 1.** Demographic and clinical description of the study sample.

|  | Total sample<br>N=21,098 | Women<br>N=9,207 | Men<br>N=11,891 |
|---|---|---|---|
| **Demographics, Anthropometry** |  |  |  |
| Age (years) | 47.0 (12.2) | 47.5 (12.2) | 46.6 (12.2) |
| Height (cm) | 173.3 (9.5) | 165.7 (6.6) | 179.2 (6.9) |
| Weight (kg) | 79.5 (16.1) | 70.7 (14.3) | 86.3 (14.0) |
| BMI (kg/m2) | 26.4 (4.6) | 25.8 (5.1) | 26.8 (4.0) |
| Waist circumference (cm) | 90.4 (13.3) | 84.5 (12.8) | 94.9 (11.9) |
| Fat mass (%) | 29.6 (8.9) | 35.6 (7.6) | 24.9 (6.8) |
| Fat mass index (kg/m2) | 18.5 (3.6) | 18.6 (4.1) | 18.4 (3.2) |
| Lean mass index (kg/m2) | 7.9 (1.2) | 7.2 (1.1) | 8.4 (0.9) |
| Handgrip strength (kg) | 41.2 (11.9) | 30.7 (5.7) | 49.2 (8.7) |
| Number of individuals with low handgrip strength (%) | 229 (1.1) | 116 (1.3) | 113 (1.0) |
| **Blood pressure** |  |  |  |
| Systolic blood pressure (mmHg) | 127.1 (15.7) | 122.4 (16.0) | 130.7 (14.4) |
| Diastolic blood pressure (mmHg) | 78.8 (9.9) | 76.8 (9.7) | 80.3 (9.7) |
| Hypertension (%) | 7599 (36.0) | 2717 (29.5) | 4882 (41.1) |
| Antihypertensive drug (%) | 3514 (16.7) | 1441 (15.7) | 2073 (17.4) |
| Heart rate (bpm) | 69.9 (10.5) | 71.1 (10.0) | 68.9 (10.7) |
| **Blood lipids** |  |  |  |
| Triglycerides (mmol/l) | 1.6 (1.1) | 1.3 (0.8) | 1.8 (1.2) |
| LDL cholesterol (mmol/l) | 3.3 (0.9) | 3.2 (0.9) | 3.4 (0.9) |
| HDL cholesterol (mmol/l) | 1.5 (0.4) | 1.7 (0.4) | 1.4 (0.3) |
| Total cholesterol (mmol/l) | 5.3 (1.0) | 5.4 (1.1) | 5.3 (1.0) |
| Hypercholesterolemia (%) | 4218 (20.1) | 1769 (19.3) | 2449 (20.7) |
| Lipid lowering drug (%) | 1092 (5.2) | 405 (4.4) | 687 (5.8) |
| **Diabetes** |  |  |  |
| Serum HbA1c<sup>a</sup> (mmol/mol) | 35.6 (5.9) | 35.5 (5.4) | 35.7 (6.1) |
| Diabetes (%) | 748 (3.5) | 331 (3.6) | 417 (3.5) |
| Antidiabetic drug (%) | 516 (2.4) | 184 (2.0) | 332 (2.8) |
| **Further lab parameters** |  |  |  |
| hsCRP<sup>b</sup> *(mg/l) | 1.0 [1.6] | 1.1 [2.1] | 0.9 [1.3] |
| Cystatin C<sup>c</sup> (mg/l) | 0.8 (0.1) | 0.8 (0.1) | 0.8 (0.1) |
| Creatinine (µmol/l) | 73.7 (15.1) | 64.6 (10.5) | 80.8 (14.2) |
| **Life style parameters** |  |  |  |
| Physically active (%) | 18413 (87.3) | 7978 (86.7) | 10435 (87.8) |
| Smoking status (%) |  |  |  |
| Never | 10817 (51.3) | 5104 (55.4) | 5713 (48.0) |
| Current | 3987 (18.9) | 1656 (18.0) | 2331 (19.6) |
| Former | 6294 (29.8) | 2447 (26.6) | 3847 (32.4) |
| Alcohol consumption (g/day)* | 4.7 [12.0] | 2.8 [8.1] | 7.4 [14.7] |

Continuous variables are given as mean (standard deviation) or median [interquartile range], where indicated by asterisk. Categorized variables are given as absolute frequency and percentage. Abbreviations: hsCRP = high-sensitive C-reactive protein, eGFR = estimated glomerular filtration rate. <sup>a</sup>based on 20,991 individuals, <sup>b</sup>based on 11,660 individuals, <sup>c</sup>based on 11,659 individuals

### Demographic and clinical characteristics

Lifestyle factors, diseases and medication intake were collected according to standardized protocols by trained staff at the study center. Sex was defined as binary variable either women or men. BMI was calculated as weight divided by the square of height (kg/m^2^). Alcohol consumption per day (g/day) was derived from beverages consumed per week according to self-administered questionnaires and smoking was categorized (never, current, former). Individuals were considered physically active (yes/no) if they met World Health Organization recommendations of >= 600 MET-minutes per week. Hypertension (yes/no) was defined as self-reported physician-diagnosed hypertension, taking antihypertensive drugs or measured systolic blood pressure >= 140 mmHg or diastolic blood pressure >= 90 mmHg. Diabetes (yes/no) was defined on the basis on self-reported physician-diagnosis. Serum parameters were measured using standard laboratory procedures and included triglycerides, high-density lipoprotein (HDL), low-density lipoprotein (LDL), glycated hemoglobin (HbA1c), high-sensitive C-reactive protein (hs-CRP), cystatin C and creatinine. Estimated glomerular filtration rate (eGFR) was derived using the MDRD formula. Medication intake (yes/no) included antihypertensive, antidiabetic and lipid-lowering drugs. Handgrip strength (HGS) was measured using Jamar dynamometers and the maximum value of two measurements was used. Low HGS was defined as values below 18 kg for women and below 29 kg for men^22^. Lean mass, based on bioimpedance measurement (seca Body Composition Analyzer 515) at 50 Hz^23^, was calculated according to Kyle et al.^24^ and divided by height^2 to derive lean mass index. Fat mass was calculated by subtracting fat free mass from body weight. Fat mass index was derived as the fat mass per height^2.

### Statistical methods

Sample description is given as mean and standard deviation or median and interquartile range for continuous variables and as absolute frequencies and percentage for categorical variables. We used linear regression models to assess the association of adipose tissues and cardiac geometry and function with two different adjustments. The base model was adjusted for age, sex and BMI and the full model was additionally adjusted for hypertension, self-reported diabetes, triglycerides, smoking status, alcohol consumption, physically activity and taking lipid lowering medication. We evaluated sex-specific effects using an additive interaction term between exposure adipose tissue and sex in all models and additionally calculated sex-specific models. As exploratory analysis we tested whether CBC markers mediated sex-specific effects of adipose tissues using the *mediate* package in R based on causal mediation analysis^25^. Samples for the exploratory mediation analysis were compared with the analysis sample using t-test and chi-square test. For statistical analyses hepatic fat was log-transformed due to its skewed distribution. All adipose tissue exposures, cardiac geometry and function parameters and CBC markers were standardized and scaled to a mean equal to zero and standard deviation equal to one to allow for a comparison of effect estimates. Results are given as beta coefficients representing the SD change in cardiac outcome per one SD increase in adipose tissue. An association was considered statistically significant if p-value <= 0.05 after FDR correction for multiple testing (8 tests). All analyses were conducted in R using version 4.4.0.

## Results

### Study sample

The sample comprised n=9,207 women and n=11,891 men (Figure 1). For women and men mean age was 47.5 years and 46.6 years, and average BMI was 25.8 kg/m^2^ and 26.8 kg/m^2^ , respectively (Table 1). Both women and men were physically active (86.7% vs 87.8%), while women were more likely never smokers (55.4% vs. 48%). For men proportions of arterial hypertension were higher (41.1% vs 29.5%), while diabetes proportion was similar in both groups (3.6% vs 3.5%).

**Figure 1.**
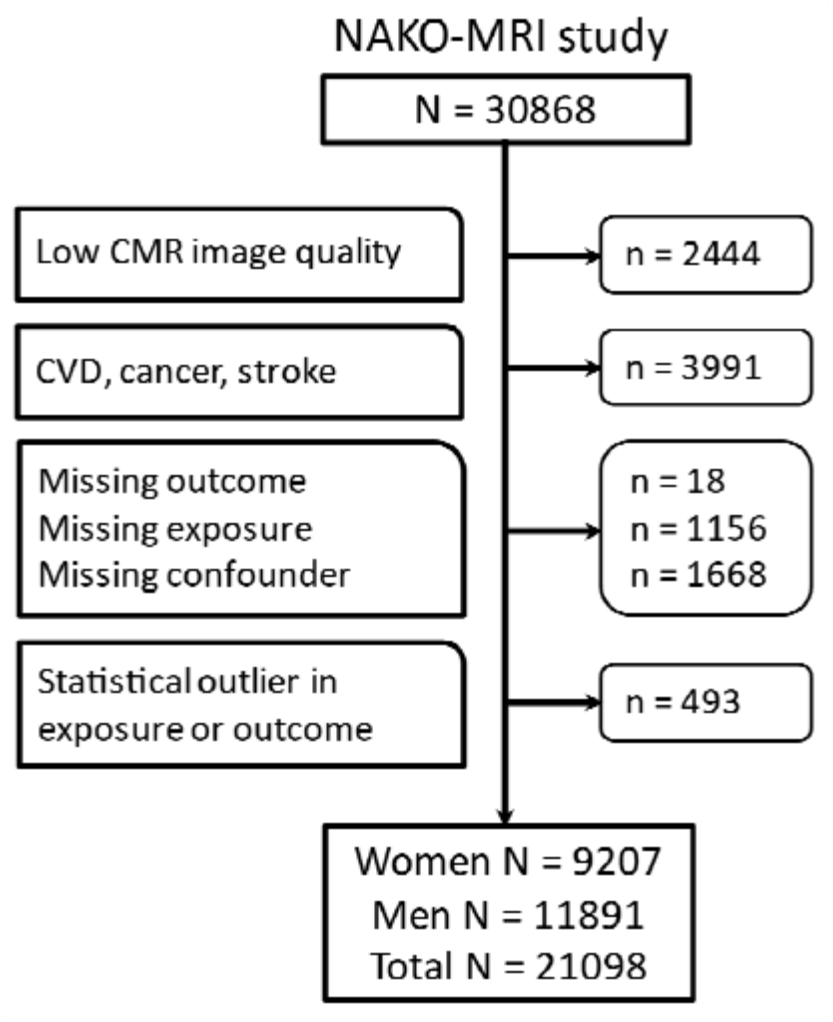
Study participant flowchart. The final samples comprised of n=9,207 women and n=11,891 men who met the inclusion criteria. CMR = cardiac magnetic resonance. CVD comprised myocardial infarction, angina pectoris, heart failure, arrhythmia, peripheral artery disease, stroke and statistical outlier were defined as values below or above 4 standard deviations from the mean.

Values of cardiac geometry and function outcomes showed sex-specific differences (Table 2). Regarding main exposures, women had higher SAT (7.5l vs. 6.1l) and higher SMFF (18.2% vs. 16.0%) compared to men, but lower VAT (2.2l vs. 4.3l) and lower median hepatic fat (2.6% vs. 4.1%, Table 2). Regarding additional exposures, women had higher IMAT (14.3l vs. 12.6l), but lower BMFF (45% vs. 49.3%), pancreas fat (11.7% vs. 17.4%) and kidney sinus fat (44.7% vs. 52.5%) compared to men (Table 2).

**Table 2.** Cardiac geometry and function outcomes and adipose tissue exposures.

|  | Total sample<br>N=21,098 | Women<br>N=9,207 | Men<br>N=11,891 |
|---|---|---|---|
| **Cardiac geometry and function outcome** |  |  |  |
| LV end-diastolic volume (LVEDV, ml) | 143.4 (33.0) | 126.8 (24.2) | 156.3 (33.1) |
| LV end-diastolic volume, indexed (ml/m<sup>1.7</sup>) | 56.0 (10.5) | 53.6 (9.1) | 57.8 (11.2) |
| LV end-systolic volume (LVESV, ml) | 53.0 (15.5) | 44.9 (11.1) | 59.3 (15.5) |
| LV end-systolic volume, indexed (ml/m<sup>1.7</sup>) | 20.6 (5.1) | 18.9 (4.3) | 21.9 (5.4) |
| LV stroke volume (LVSV, ml) | 90.4 (21.1) | 81.9 (16.5) | 97.0 (22.0) |
| LV stroke volume, indexed (ml/m<sup>1.7</sup>) | 35.3 (7.1) | 34.6 (6.4) | 35.9 (7.6) |
| LV myocardial mass (LVMM, g) | 114.1 (27.7) | 91.1 (14.9) | 132.0 (21.4) |
| LV myocardial mass, indexed (g/m<sup>1.7</sup>) | 44.4 (8.5) | 38.6 (5.8) | 48.9 (7.3) |
| LV wall thickness (LVWT, mm) | 7.2 (1.1) | 6.4 (0.7) | 7.8 (0.9) |
| LV wall thickness, indexed (mm/m<sup>1.7</sup>) | 2.8 (0.4) | 2.7 (0.4) | 2.9 (0.4) |
| LV cardiac output (LVCO, l/min) | 6.3 (1.5) | 5.8 (1.3) | 6.6 (1.6) |
| LV cardiac output (l/min/m<sup>1.7</sup>) | 2.4 (0.5) | 2.4 (0.5) | 2.4 (0.5) |
| LV ejection fraction (LVEF, %) | 63.2 (5.4) | 64.7 (5.0) | 62.1 (5.4) |
| LV concentricity index (LVCI, g/ml) | 0.8 (0.2) | 0.7 (0.1) | 0.9 (0.2) |
| **Adipose tissue exposure** |  |  |  |
| *Main exposures* |  |  |  |
| Subcutaneous adipose tissue (SAT, l) | 6.7 (3.5) | 7.5 (3.9) | 6.1 (3.1) |
| Visceral adipose tissue (VAT, l) | 3.4 (2.2) | 2.2 (1.4) | 4.3 (2.3) |
| Hepatic fat* (%) | 3.4 [3.9] | 2.6 [2.4] | 4.1 [5.1] |
| Skeletal muscle fat fraction (SMFF, %) | 16.9 (3.9) | 18.2 (3.9) | 16.0 (3.7) |
| *Additional exposures* |  |  |  |
| Pancreas fat (%) | 15.0 (9.1) | 11.7 (7.7) | 17.4 (9.4) |
| Bone marrow adipose tissue (BMAT, %) | 47.4 (12.3) | 45.0 (14.0) | 49.3 (10.5) |
| Intramuscular adipose tissue (IMAT, l) | 13.4 (6.2) | 14.3 (6.0) | 12.6 (6.3) |
| Kidney sinus fat (%) | 49.1 (11.7) | 44.7 (11.2) | 52.5 (10.9) |

Continuous variables are given as mean (standard deviation) or as median [interquartile range] indicated by asterisk.

### Sex-specific associations of adipose tissues with cardiac geometry and function

The base model adjusted for age, BMI and sex:adipose tissue interaction, showed 31 significant associations between main adipose tissue exposures and cardiac geometry and function outcomes. Of those, 23 showed significant sex:adipose tissue interaction (Supplementary Table 2). Higher VAT (β = 0.29, 95% CI [0.26; 0.31]), hepatic fat (β = 0.21, 95% CI [0.19; 0.23]) and SMFF (β = 0.07, 95% CI [0.05; 0.1]) were associated with higher LVCI (Supplementary Figure 1, Supplementary Table 2), with larger effect sizes in women. Figure 2 contains CMR images to illustrate the inverse association beyond BMI by individuals with a BMI of 27.5 kg/m^2^ , which show increasing cardiac mass with decreasing VAT. Additionally, higher hepatic fat was associated with higher LVWT (β = 0.11, 95% CI [0.09; 0.13]) and LVEF (β = 0.03, 95% CI [0; 0.05]), and again this effect was more pronounced in women (hepatic fat, LVWT: β = 0.12, 95% CI [0.1; 0.14]) than in men (hepatic fat, LVWT: β = 0.05, 95% CI [0.03; 0.07]) (Supplementary Figure 1, Supplementary Table 2). All other associations of main exposures with cardiac geometry and function were inverse (Supplementary Figure 1, Supplementary Table 2).

**Figure 2.**
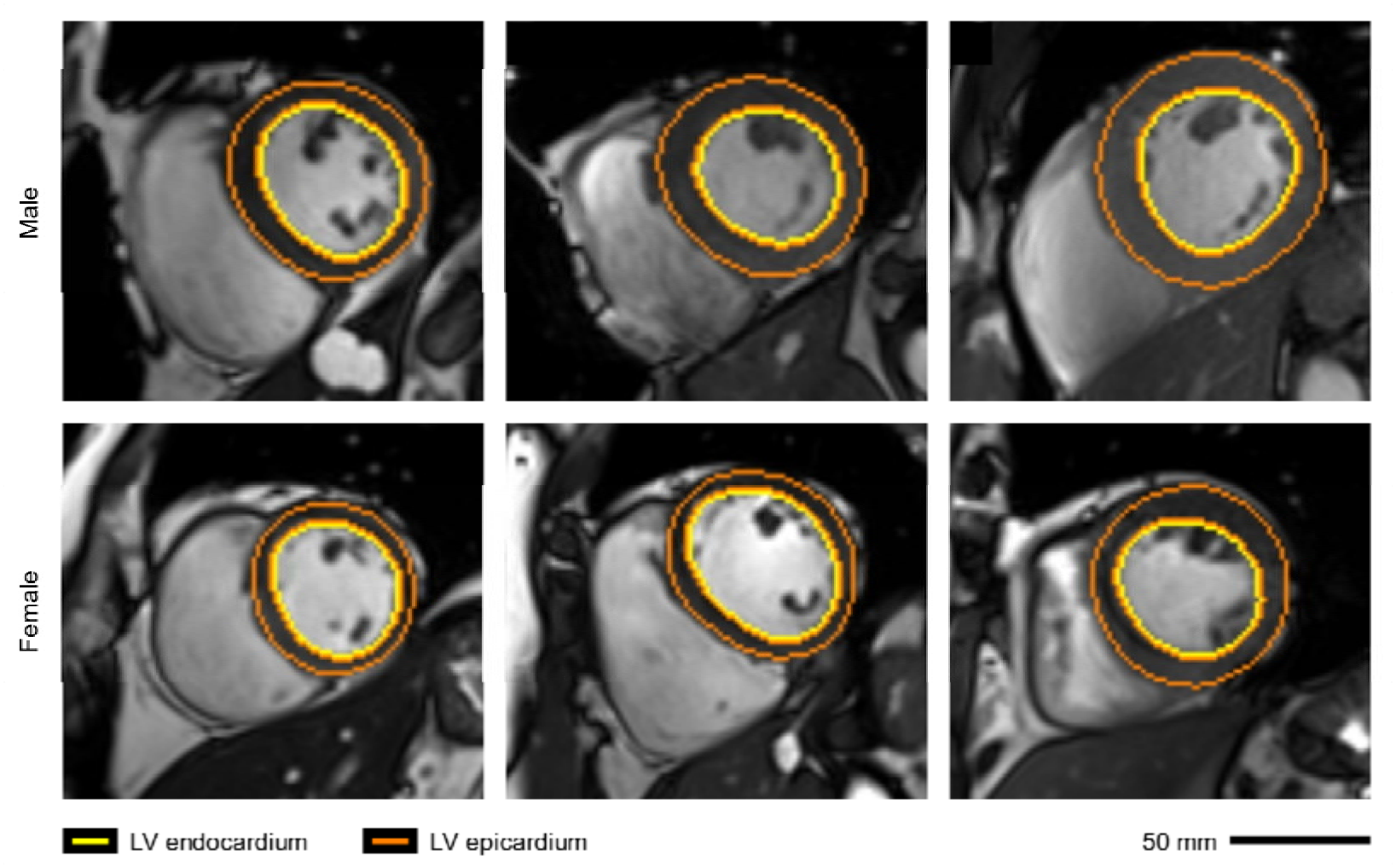
Cardiac magnetic resonance images from three men in the upper panel and three women in the lower panel. All individuals are between 40 and 50 years old with a BMI of 27.5 kg/m^2^. From left to right images are sorted according to increasing myocardial mass and decreasing VAT.

Among the additional exposures higher pancreas fat was associated with higher LVCI, and again this effect was stronger in women (β = 0.13, 95% CI [0.11; 0.16]) than in men (β = 0.04, 95% CI [0.02; 0.06]). BMFF and LVCI also showed a stronger association in women (β = 0.05, 95% CI [0.03; 0.07]) than in men (β = 0.03, 95% CI [0.02; 0.05]) (Supplementary Figure 2, Supplementary Table 2).

The association of SAT with LVCI was less pronounced compared to that of VAT and hepatic fat, and less pronounced in women compared to men (β = -0.05, 95% CI [-0.1; 0] vs. β = -0.09, 95% CI [-0.12; -0.06], Figure 4, Supplementary Table 3). In contrast, associations of SAT with LVWT were stronger in women (β = - 0.61, 95% CI [-0.65; -0.57]) compared to men (β = -0.52, 95% CI [-0.55; -0.49], Figure 4, Supplementary Table 3). Associations between SAT and LVMM showed similar effect sizes in women (β = -0.53, 95% CI [-0.57; -0.48]) and men (β = -0.52, 95% CI [-0.55; -0.49], Figure 4, Supplementary Table 3). Notably, the associations of SAT with LVWT and LVMM were the strongest across all associations.

While all main adipose tissues were associated with lower LVSV, VAT showed the strongest association in men (β = -0.44, 95% CI [-0.47; -0.4]), and SAT the strongest in women (β = -0.47, 95% CI [-0.52; -0.42] vs. β = -0.32, 95% CI [-0.35; -0.28], Figure 4, Supplementary Table 3). Patterns for LVCO were similar.

Among the additional adipose tissue exposures, 28 associations remained significant after full adjustment, with 17 significant sex:adipose tissue interactions (Supplementary Table 3). Higher pancreas fat, renal sinus fat and BMFF were associated with higher LVCI only in women (pancreas fat β = 0.07, 95% CI [0.04; 0.09]) (Supplementary Figure 3, Supplementary Table 3). In men, higher pancreas fat was associated with lower LVMM and LVWT (LVMM β = -0.21, 95% CI [-0.23; -0.19]) (Supplementary Figure 3, Supplementary Table 3). In both women and men, all additional adipose tissue exposures were associated with lower LVSV (e.g. pancreas fat β = -0.19, 95% CI [-0.21; -0.16] in men and β = -0.21, 95% CI [-0.24; -0.19] in women) (Supplementary Figure 3, Supplementary Table 3).

**Figure 3.**
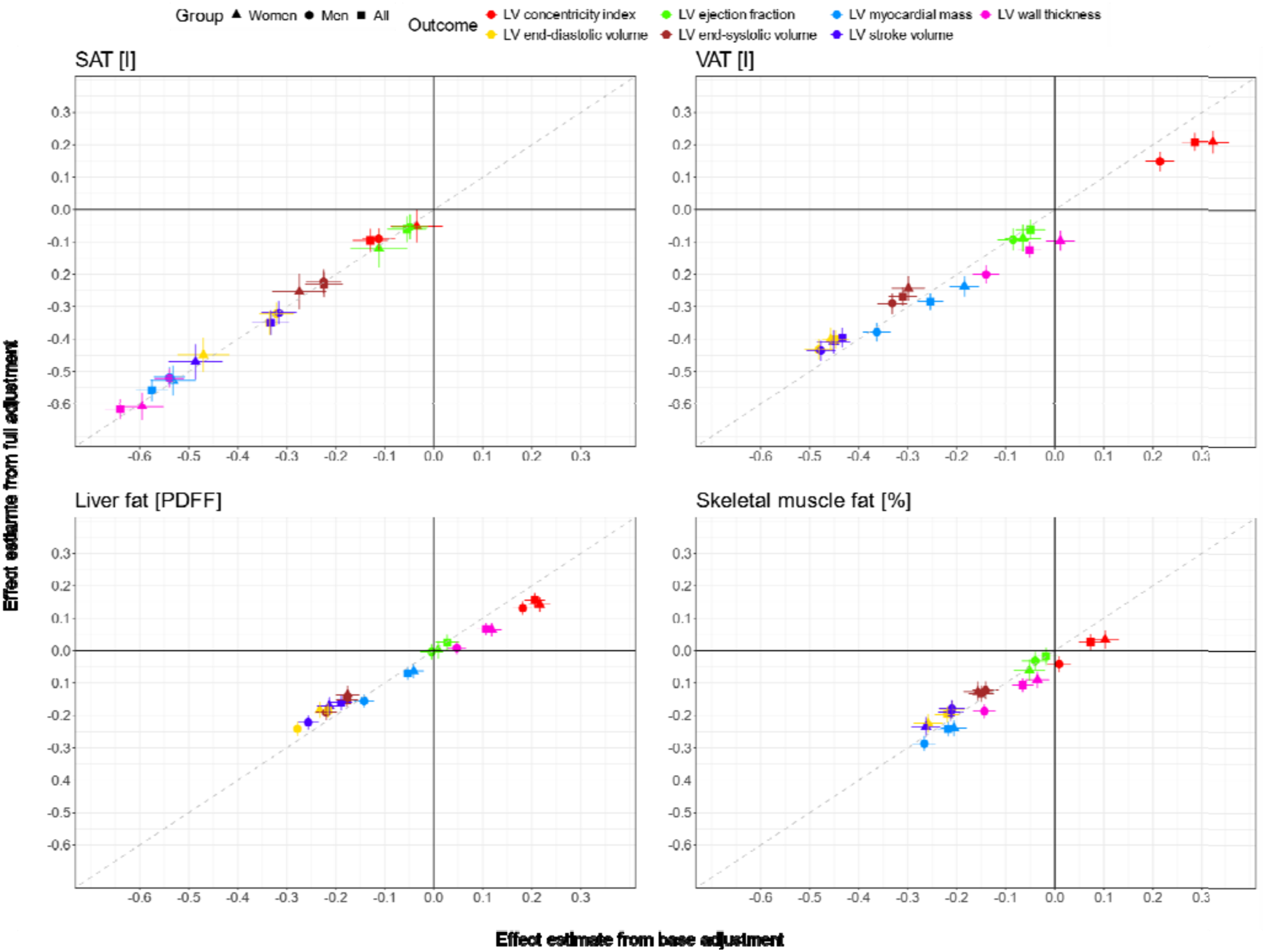
Comparison of main exposure effect estimates from the base model and the fully adjusted model for the main exposures. Estimates and confidence intervals from the base model are shown on the x-axis and from the fully adjusted model on the y-axis. The color indicates the outcome, a triangle represents women, a circle represents men and a square represents all together. Abbreviations: SAT = subcutaneous The fully adjusted model showed 31 significant associations with similar effect sizes as in the base model (Figure 3) and 22 significant sex:adipose tissue interactions for the main exposures (Supplementary Table 3). Again, higher VAT and hepatic fat were associated with higher LVCI, and these effects were larger in women (hepatic fat: β = 0.14, 95% CI [0.12; 0.17] vs. β = 0.13, 95% CI [0.11; 0.15]) (Figure 4, Supplementary Table 3). While higher SMFF was associated with higher LVCI in women (β = 0.03, 95% CI [0.01; 0.06]), the association was inverse for men (β = -0.04, 95% CI [-0.07; -0.02], Figure 4, Supplementary Table 3). Furthermore, in women higher hepatic fat was associated with higher LVWT (β = 0.06, 95% CI [0.04; 0.09]), whereas the association in men was not statistically significant (Figure 4, Supplementary Table 3). Higher VAT, hepatic fat and SMFF were associated with lower LVMM, and this effect was more pronounced in men (e.g. hepatic fat: β = -0.16, 95% CI [-0.18; -0.14] in men vs. β = -0.06, 95% CI [-0.08; -0.04] in women).

**Figure 4.**
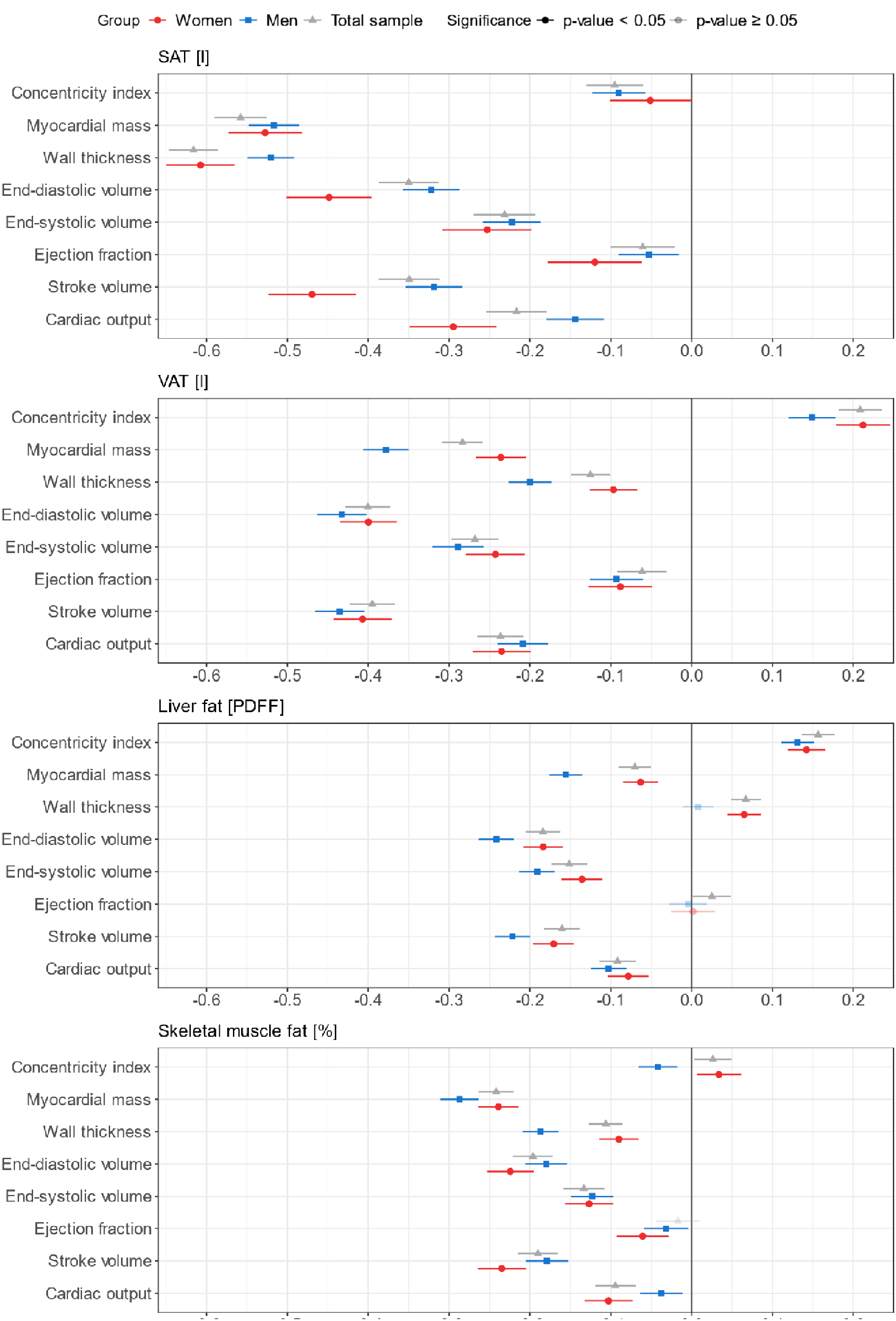
Associations of main adipose tissue exposures with indexed cardiac geometry and function. Associations for women are shown in red, for men in blue and for all together in grey. P-values < 0.05 are shown in bold. Models for the total sample were additionally adjusted for sex. All exposures and outcomes were scaled by subtracting mean and dividing by SD.

### Exploratory mediation analysis of CBC markers

Samples for the exploratory mediation analysis differed statistically significantly from the analysis sample in most variables, although differences were clinically not relevant (Supplementary Table 1). For SAT, CBC markers were statistically significant mediators of the associations of AT and cardiac remodeling parameters, however, mediated proportions were negligible (max. 2%) (Supplementary Table 4). In comparison, red cell markers mediated the association of VAT on LVCI and LVMM with up to 17% in men (Figure 5A+B). For hepatic fat, red cell markers showed the largest mediating effect on LVMM in women (12%) and for LVCI in men (11%) (Supplementary Table 4). For SMFF, platelet count and different leucocytes showed small mediating effects (Supplementary Table 4). Platelet count showed the largest mediating effect in women (7%) (Figure 5D, Supplementary Table 4).

**Figure 5.**
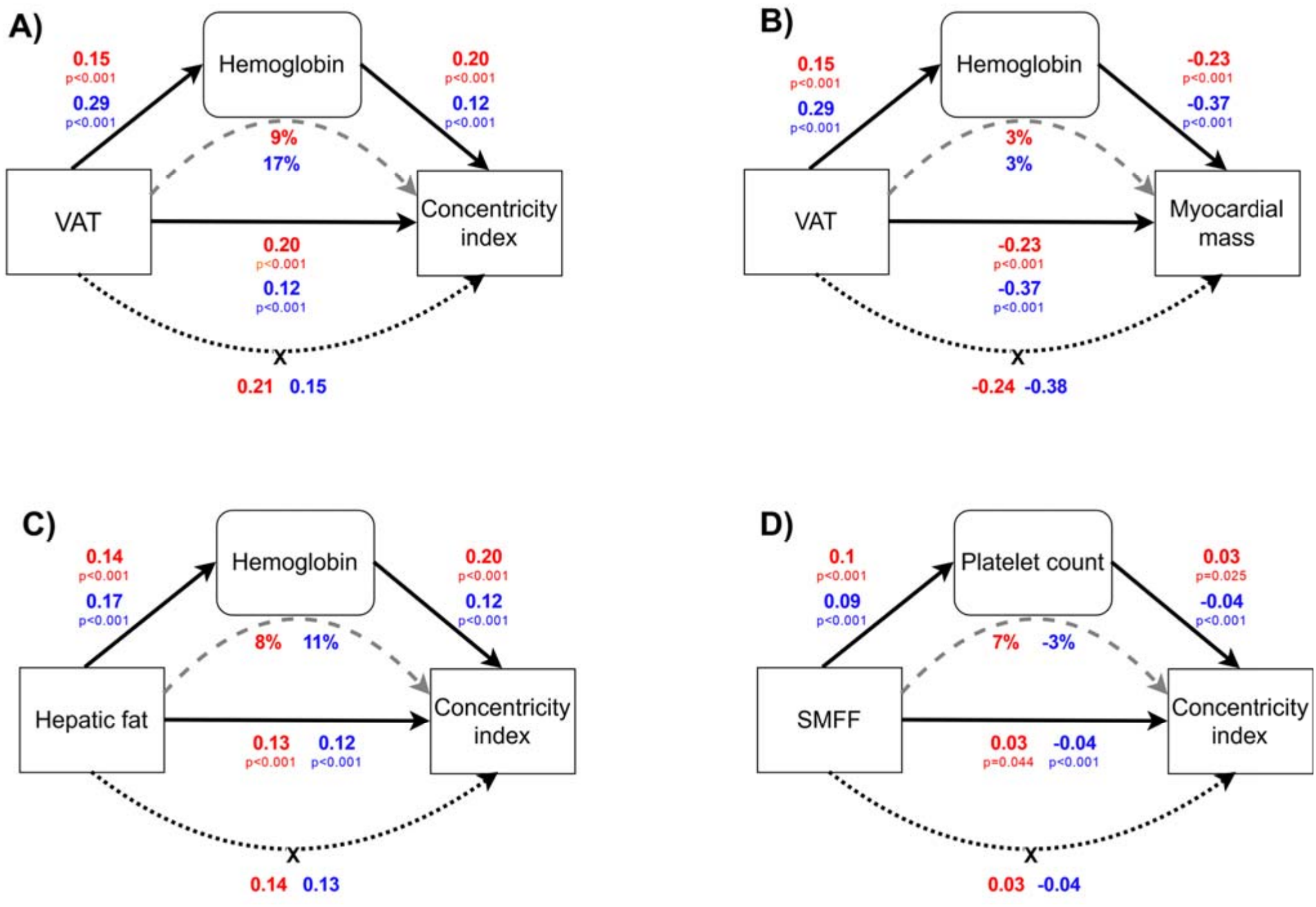
Example results from the mediation analysis. Solid arrows show direct effects of the exposure on the outcome and potential mediator and the direct effect from the potential mediator on the outcome; the dotted arrow shows the total effect; the dashed arrow shows the mediated proportions. Effect estimates and p-values for women are shown in red and for men in blue.

## Discussion

In this large population-based sample with individuals free of overt CVD we investigated sex-specific associations of eight distinct adipose tissues and cardiac geometry and function. We found that after adjusting for BMI, VAT and hepatic fat showed the strongest unfavorable associations with LV concentricity. These associations were stronger in women, but partial mediation by CBC marker was stronger in men. SAT showed the strongest unfavorable association in women for stroke volume and cardiac output, without substantial mediation by CBC markers. SMFF showed an unfavorable association with concentricity and stroke volume in women.

### Association of SAT and VAT with cardiac geometry and function

SAT and VAT are the two major adipose tissue depots in the human body. They account for the majority of body fat and exhibit distinct metabolic properties. In our analysis, SAT was inversely associated with LVCI (favorable direction), with a stronger effect size in men. At the same time SAT was inversely associated with LVMM, LVWT and function parameters with stronger effect sizes in women. Considering all inverse associations this suggests that SAT may be linked to a cardiac pattern characterized by overall smaller hearts without hypertrophy, but nevertheless declined function. VAT showed a positive association with LVCI (unfavorable direction) with a stronger effect size in women, while its associations with LVMM and LVWT were inverse and stronger in men. This may suggest an association with smaller hearts with concentric remodeling and declined function (Figure 2). The sex-specific patterns suggest that SAT and VAT may influence cardiac geometry and function also through sex-specific mechanisms.

Other population-based cohort studies confirm the associations with LVCI, but sex-specific effects differ among studies. For example, in the multi-ethnic study of atherosclerosis (MESA), a positive association of VAT and LVCI was found as well, whereas no association was observed for SAT^26^. In the population-based Dallas heart study, in individuals without heart failure, VAT was positively associated with LVCI in men only, whereas in our analysis the effect was stronger in women^27^. Both studies, MESA and the Dallas heart study comprise smaller sample sizes than the NAKO-MRI study potentially explaining differences in findings. Additionally, both studies are multiethnic and ethnic differences may also contribute to different findings. Increased LVCI is a precursor for heart failure^28^, for which VAT is a stronger predictor in women compared to men^29^, complementing the larger effect in women observed in our analysis at preclinical stages. Similar sex-specific trends were found for major adverse cardiac events^30^ and metabolic diseases such as diabetes^31^.

Possible explanations for VAT increasing LVCI include higher metabolic activity of VAT with increased secretion of cytokines and lower secretion of beneficial adipokines, higher endocrine receptor density in VAT^32^ or increased hemodynamic stress^33^. The latter, increased hemodynamic stress due to increased blood volume, might arise from increased erythropoiesis, potentially driven by higher leptin secretion of adipose tissue stimulating erythropoiesis^34^. This is a plausible explanation for the findings from our exploratory mediation analysis, in which higher hemoglobin or red blood cell count mediated the sex-specific association of VAT with LVCI. Although the overall VAT–LVCI association was stronger in women, the mediation by hemoglobin/RBC was more pronounced in men. Based on these findings we hypothesize that mechanisms related to increased blood volume may be particularly relevant in men, whereas other pathways likely dominate in women. For example, in prior analyses of the KORA cohort study we combined metabolomics with cardiac function and structure^35^ as well as with adipose tissue^36^. Overlapping metabolites could indicate different pathways, for example increased lysophosphatidylcholines were associated with favorable cardiac function and decreased adipose tissues. The associations of metabolomics and adipose tissue also showed sex-specific effects^36^. This underscores the importance of sex-specific analyses also in mechanistic studies of adiposity and cardiac remodeling.

Although VAT was positively associated with LVCI, its associations with LVMM and LVEDV were inverse and more pronounced in men. Given that LVCI reflects the ratio of LVMM-to-LVEDV, this pattern suggests a disproportionate reduction in LVEDV relative to LVMM, consistent with smaller ventricular size and concentric remodeling. However, evidence from prior studies remains inconsistent. In individuals from the UK Biobank VAT was positively associated with LVMM only in women after adjusting for total body fat and lean mass^30^. In the Dallas Heart Study VAT and SAT showed positive and inverse associations depending on obesity status, while associations with LVWT were positive^27^. In the MESA study obesity-stratified analyses showed a similar pattern as in our study, with a stronger inverse association for SAT and LVMM compared to VAT^26^.

Regarding function parameters, inverse associations of SAT with stroke volume, cardiac output, EDV and ESV were stronger for women in our analysis. In contrast, VAT showed stronger associations for men with stroke volume, EDV and ESV. Similarly to our results VAT showed inverse associations with function parameters in the UK Biobank, however, without pronounced sex differences^30^.

Taken together, higher VAT may relate to disproportionate reductions in left ventricular EDV and LV mass consistent with concentric remodeling. In comparison, higher SAT may relate to more proportional reductions in left ventricular EDV and LV mass reflecting potentially less adverse remodeling.

### Association of hepatic fat and skeletal muscle fat with cardiac geometry and function

Associations of ectopic adipose tissues with cardiac geometry and function were generally weaker than those of SAT and VAT, although the directions were mostly consistent with VAT. For example, the association of hepatic fat with LVCI was comparable to the association of VAT with LVCI and effect sizes were stronger in women. Sex differences in the associations of liver fat have already been established, with increased liver fat conferring a higher risk for clinical heart failure^37^, diabetes^5^ and hypertension^38^ in women compared to men. Additionally, hepatic fat was associated with higher LVWT only in women, suggesting an association with more concentric hypertrophic pattern in women. While for men the association with LVWT was inverse, hence a concentric pattern of smaller hearts with stable wall thickness and declined function may be supported.

Partially consistent with our findings, a study from the UK Biobank reported associations of hepatic fat with increased LVCI and declined cardiac function^39^. However, in contrast to our results, that study found a positive association with LVMM^39^. Similarly to our results, the CARDIA study found a positive association with LVWT, although no significant sex:hepatic fat interaction was detected^40^. In the Framingham Heart study, a cross-sectional analysis of CT-measured hepatic fat and echocardiography-based cardiac parameters supports our findings before adjustment for BMI^41^. However, these associations did not remain significant after adjusting for BMI^41^.

A potential explanation for these associations is the liver-heart-axis, a bidirectional link in which each influences health and disease in the other^42^. Pathophysiological mechanisms likely involve metabolic, inflammatory and hemodynamic pathways^43^. Systemic inflammation is enhanced by the accumulation of hepatic fat, representing a main driver of this pathophysiological connection, particularly for left ventricular hypertrophy. This is consistent with our results from the exploratory mediation analysis, in which hemoglobin and hematocrit, and to lesser extent leukocyte-based inflammatory markers mediated associations with LVCI and LVWT, suggesting both hemodynamics and low-grad inflammation to play a role in this association.

Although muscle health is a strong predictor for CVD^44^ and total mortality^45^, analyses in subclinical cardiac remodeling are scarce. In our analysis, women showed a stronger inverse association of SMFF with LVMM than with LVEDV, again resulting in an association with higher LVCI. Considering the inverse association with LVWT this is consistent with a remodeling pattern characterized by smaller hearts with greater concentricity and declined function, in line with the pattern seen for VAT. In comparison, for men SMFF was inversely associated with all cardiac parameters which is consistent with smaller hearts with declined function rather than a clear hypertrophic pattern in line with the pattern of SAT. In our analyses of additional exposures, intramuscular fat showed a similar trend, while the association with LVCI in women was not significant and effect estimates were generally attenuated. In the UK Biobank muscle fat infiltration in the anterior thighs was positively associated with LVMM, LVEDV and LVESV only in women, however, the associations were observed in the opposite direction to those found in our analysis^30^. Differences may result from different confounder adjustment as we considered BMI and Hartmann et al. VAT and total body fat as confounders or due to differences in adipose tissue quantification as in our analysis total skeletal muscle fat fraction was used. A study of a small Swedish cohort (N=92) did not find associations of SMFF and cardiac parameters^46^ and in individuals with coronary artery disease, increased IMAT showed an increased risk for MACE^6^. Sarcopenia, a condition of declined skeletal muscle mass, function and potentially fatty infiltration is highly prevalent in heart failure^47^. This combination is associated with declined ejection fraction and decreased cardiac mass^48^ leading to the suggestion of a cardiac sarcopenia phenotype^49^. In our analyses we observed associations of higher adipose tissue with lower cardiac mass irrespectively of overall BMI and adipose tissue location, which may support the existence of such a phenotype and provides additional evidence for its clinical relevance; however, these results remain observational and causality cannot be inferred.

### Association of additional adipose tissues with cardiac function and structure

Among the additional exposures (pancreas fat, renal sinus fat and bone marrow fat), renal sinus fat and pancreas fat showed the strongest associations and an association pattern comparable to VAT and hepatic fat. Pancreas fat showed a positive association with LVCI only in women, while an inverse association with LVWT was only significant in men. Previously, pancreatic steatosis was associated with increased LVCI and decreased function parameters confirming our results, however, without sex-specific analyses^50^. Furthermore, pancreas fat is associated with incident type 2 diabetes while the risk was higher in women^51^ or with an increased risk for carotid intima-media thickness and vascular stiffness^52^.

In our analysis renal sinus fat and BMFF showed a similar pattern as pancreas with the exception that in women BMFF showed a positive association with LV ejection fraction. For both, renal sinus fat and BMFF the evidence is scarce and to the best of our knowledge this is the first study reporting such analyses with sex-specific focus. There is evidence that increased kidney fat is associated with hypertension, thereby potentially increasing the risk for adverse cardiac effects^53^. For BMFF associations with cardiac diseases, without causal implications, are reported^54^, while evidence for associations with cardiac impairments before overt CVD is lacking. BMFF differs from other ectopic as physiologically up to 70% of the marrow volume is adipose tissue with endocrine, metabolic and hematopoietic functions^55^. A direct link to CVD is not yet established in human^56^, however, indirect pathways through metabolic diseases such as diabetes^57^ warrant further longitudinal studies on the role of BMFF in cardiac diseases.

### Strength and limitations

The NAKO-MRI comprises a larger sample size than other population-based cohort studies such as MESA, the Dallas Heart study or the Framingham Heart study, providing high statistical power. Additionally, it uses MRI, which is the gold-standard in imaging and free of ionizing radiation. Compared to UK Biobank the NAKO-MRI sample shows a broader age range including relatively younger individuals. This enables to capture associations at comparable younger age. While our study is limited by the cross-sectional study design, implications about effect direction or causal effects are not possible. Furthermore, the MRI sample has certain exclusion criteria due to MRI contraindications which could selection bias and constitutes a non-representative sample. Additionally, our sample lacks a replication sample of equally large size.

### Conclusion

Our analysis shows that differences between women and men exist in the association between adipose tissue distribution and cardiac function and structure independently of BMI, even in preclinical CVD stages. In women, VAT, hepatic fat and SMFF were more strongly associated with adverse cardiac remodeling, whereas in men associations appeared to be more strongly mediated by inflammation. These findings support that sex-specific pathophysiological mechanisms may underlie the relationship between adipose tissue distribution and cardiovascular disease, warranting further mechanistic studies and early prevention strategies that account for sex differences.

## Data Availability

Access to and use of NAKO (German National Cohort) data and biosamples can be obtained via an electronic application portal (https://transfer.nako.de/transfer/index).

## Acknowledgement

We thank all participants who took part in the NAKO study and the staff of this research initiative. Ethical approval The study was conducted in accordance with the Declaration of Helsinki. All local ethics committees of the respective study centers approved the study. All participants gave written informed consent.

## Contribution

Conceptualization: SR, JM; Methodology: JM, SR; Formal analysis: JM; Resources: FB, CS, CLS, PMF, HB, CMF, AK, LK, TG, MRPM, TNon, TNor, TNi, AP, SNW, HUK, JSM, RTS, BB, MJ, LK, EK, MR, JW, ; Investigation: JM, SR; Data Curation: JM, SR; Writing - Original Draft: JM, SR; Writing - Review & Editing: JM, SR, TG, LK, AK, SNW, HB, TNon, TNor, TNi, PMF, FB, CMF, JSM, CS, CLS, TH, MF, RTS, BB, MJ, LK, MRPM, AP, HUK, EK, MR, JW ; Visualization: JM, CS; Supervision: SR Competing interests CLS, FB: Siemens Healthineers Speaker Bureau and unrestricted research grant unrelated to this work and Bayer Healthcare Speaker Bureau. All other authors declare no competing interest.

## References

1. Global, regional, and national prevalence of adult overweight and obesity, 1990-2021, with forecasts to 2050: a forecasting study for the Global Burden of Disease Study 2021. Lancet 2025; 405: 813–838.

2. Rao VN, Bush CG, Mongraw-Chaffin M, et al. Regional Adiposity and Risk of Heart Failure and Mortality: The Jackson Heart Study. J Am Heart Assoc 2021; 10: e020920.

3. Ladeiras-Lopes R, Sampaio F, Bettencourt N, et al. The Ratio Between Visceral and Subcutaneous Abdominal Fat Assessed by Computed Tomography Is an Independent Predictor of Mortality and Cardiac Events. Rev Esp Cardiol (Engl Ed) 2017; 70: 331–337.

4. Porter SA, Massaro JM, Hoffmann U, et al. Abdominal subcutaneous adipose tissue: a protective fat depot? Diabetes Care 2009; 32: 1068–1075.

5. Cho Y, Chang Y, Ryu S, et al. Nonalcoholic fatty liver disease without overlapping metabolic-associated fatty liver disease and the risk of incident type 2 diabetes. Liver Int 2023; 43: 2445–2454.

6. Souza Ana Carolina do A H, Troschel AS, Marquardt JP, et al. Skeletal muscle adiposity, coronary microvascular dysfunction, and adverse cardiovascular outcomes. Eur Heart J 2025; 46: 1112–1123.

7. Bredella MA. Sex Differences in Body Composition. Adv Exp Med Biol 2017; 1043: 9–27.

8. Lumish HS, O’Reilly M and Reilly MP. Sex Differences in Genomic Drivers of Adipose Distribution and Related Cardiometabolic Disorders: Opportunities for Precision Medicine. Arterioscler Thromb Vasc Biol 2020; 40: 45–60.

9. Kammerlander AA, Lyass A, Mahoney TF, et al. Sex Differences in the Associations of Visceral Adipose Tissue and Cardiometabolic and Cardiovascular Disease Risk: The Framingham Heart Study. J Am Heart Assoc 2021; 10: e019968.

10. Jung M, Reisert M, Rieder H, et al. Association Between Body Composition and Cardiometabolic Outcomes A Prospective Cohort Study. Ann Intern Med 2025; 178: 1561–1570.

11. Schlett CL, Lorbeer R, Arndt C, et al. Association between abdominal adiposity and subclinical measures of left-ventricular remodeling in diabetics, prediabetics and normal controls without history of cardiovascular disease as measured by magnetic resonance imaging: results from the KORA-FF4 Study. Cardiovasc Diabetol 2018; 17: 88.

12. van Hout, Max J P, Dekkers IA, Westenberg JJM, et al. The impact of visceral and general obesity on vascular and left ventricular function and geometry: a cross-sectional magnetic resonance imaging study of the UK Biobank. Eur Heart J Cardiovasc Imaging 2020; 21: 273–281.

13. Alotaibi MM, Alrashdi NZ, Almutairi Pt MK, et al. Association of adipose tissue infiltration with cardiac function: scoping review. Adipocyte 2025; 14: 2489467.

14. Flis M, Schuppert C, Full PM, et al. Sex- and age-related cardiac remodelling and its association with risk factors – Results from Cardiovascular Magnetic Resonance Imaging in the German National Cohort (NAKO). medRxiv 2026: 2026.03.31.26349814.

15. Peters A, Greiser KH, Göttlicher S, et al. Framework and baseline examination of the German National Cohort (NAKO). Eur J Epidemiol 2022; 37: 1107–1124.

16. Bamberg F, Kauczor H-U, Weckbach S, et al. Whole-Body MR Imaging in the German National Cohort: Rationale, Design, and Technical Background. Radiology 2015; 277: 206–220.

17. Itter M-Nv, Grune E, Nonnenmacher T, et al. Prevalence and Characteristics of Steatotic Liver Disease in Germany - Magnetic Resonance Imaging in the German National Cohort (NAKO). medRxiv 2026: 2026.05.29.26354407.

18. Full PM, Schirrmeister RT, Hein M, et al. Cardiac magnetic resonance imaging in the German National Cohort (NAKO): Automated segmentation of short-axis cine images and post-processing quality control. J Cardiovasc Magn Reson 2026; 28: 101958.

19. Schulz-Menger J, Bluemke DA, Bremerich J, et al. Standardized image interpretation and post-processing in cardiovascular magnetic resonance - 2020 update Society for Cardiovascular Magnetic Resonance (SCMR): Board of Trustees Task Force on Standardized Post-Processing. J Cardiovasc Magn Reson 2020; 22: 19.

20. Schlett CL, Schuppert C, Full PM, et al. Age- and Sex-specific Reference Ranges for Cardiac Function and Structure in Germany: Cardiovascular Magnetic Resonance Imaging (CMR) in the German National Cohort (NAKO). medRxiv 2026: 2026.03.09.26347892.

21. Chirinos JA, Segers P, Buyzere ML de, et al. Left ventricular mass: allometric scaling, normative values, effect of obesity, and prognostic performance. Hypertension 2010; 56: 91–98.

22. Huemer M-T, Kluttig A, Fischer B, et al. Grip strength values and cut-off points based on over 200,000 adults of the German National Cohort - a comparison to the EWGSOP2 cut-off points. Age Ageing 2023; 52.

23. Stein MJ, Fischer B, Bohmann P, et al. Differences in Anthropometric Measures Based on Sex, Age, and Health Status: Findings From the German National Cohort (NAKO). Dtsch Arztebl Int 2024; 121: 207–213.

24. Kyle UG, Genton L, Karsegard L, et al. Single prediction equation for bioelectrical impedance analysis in adults aged 20--94 years. Nutrition 2001; 17: 248–253.

25. Imai K, Keele L and Tingley D. A general approach to causal mediation analysis. Psychol Methods 2010; 15: 309–334.

26. Abbasi SA, Hundley WG, Bluemke DA, et al. Visceral adiposity and left ventricular remodeling: The Multi-Ethnic Study of Atherosclerosis. Nutr Metab Cardiovasc Dis 2015; 25: 667–676.

27. Neeland IJ, Gupta S, Ayers CR, et al. Relation of regional fat distribution to left ventricular structure and function. Circ Cardiovasc Imaging 2013; 6: 800–807.

28. Velagaleti RS, Gona P, Pencina MJ, et al. Left ventricular hypertrophy patterns and incidence of heart failure with preserved versus reduced ejection fraction. Am J Cardiol 2014; 113: 117–122.

29. Sorimachi H, Obokata M, Takahashi N, et al. Pathophysiologic importance of visceral adipose tissue in women with heart failure and preserved ejection fraction. Eur Heart J 2021; 42: 1595–1605.

30. Hartman HS, Kim E, Carbone S, et al. Sex differences in the relationship between body composition and cardiac structure and function. Eur Heart J Cardiovasc Imaging 2025; 26: 337–348.

31. Kautzky-Willer A, Leutner M and Harreiter J. Sex differences in type 2 diabetes. Diabetologia 2023; 66: 986–1002.

32. Kang PS and Neeland IJ. Body Fat Distribution, Diabetes Mellitus, and Cardiovascular Disease: an Update. Curr Cardiol Rep 2023; 25: 1555–1564.

33. Khawaja T, Nied M, Wilgor A, et al. Impact of Visceral and Hepatic Fat on Cardiometabolic Health. Curr Cardiol Rep 2024; 26: 1297–1307.

34. Trottier MD, Naaz A, Li Y, et al. Enhancement of hematopoiesis and lymphopoiesis in diet-induced obese mice. Proc Natl Acad Sci U S A 2012; 109: 7622–7629.

35. Maushagen J, Addin NS, Schuppert C, et al. Serum metabolite signatures of cardiac function and morphology in individuals from a population-based cohort. Biomark Res 2024; 12: 31.

36. Maushagen J, Grune E, Schlett CL, et al. Serum metabolite patterns of adipose tissue distribution and body composition subphenotypes. Lipids Health Dis 2026; 25.

37. Wu S, Li Y, Zhang Y, et al. Sex and Age Differences in the Association Between Metabolic Dysfunction-Associated Fatty Liver Disease and Heart Failure: A Prospective Cohort Study. Circ Heart Fail 2024; 17: e010841.

38. Fresneda S, Abbate M, Busquets-Cortés C, et al. Sex and age differences in the association of fatty liver index-defined non-alcoholic fatty liver disease with cardiometabolic risk factors: a cross-sectional study. Biol Sex Differ 2022; 13: 64.

39. Jamialahmadi O, Tavaglione F, Rawshani A, et al. Fatty liver disease, heart rate and cardiac remodelling: Evidence from the UK Biobank. Liver Int 2023; 43: 1247–1255.

40. VanWagner LB, Wilcox JE, Colangelo LA, et al. Association of nonalcoholic fatty liver disease with subclinical myocardial remodeling and dysfunction: A population-based study. Hepatology 2015; 62: 773–783.

41. Chiu LS, Pedley A, Massaro JM, et al. The association of non-alcoholic fatty liver disease and cardiac structure and function-Framingham Heart Study. Liver Int 2020; 40: 2445–2454.

42. McCracken C, Raisi-Estabragh Z, Veldsman M, et al. Multi-organ imaging demonstrates the heart-brain-liver axis in UK Biobank participants. Nat Commun 2022; 13: 7839.

43. Capone F, Vacca A, Bidault G, et al. Decoding the Liver-Heart Axis in Cardiometabolic Diseases. Circ Res 2025; 136: 1335–1362.

44. Knowles R, Carter J, Jebb SA, et al. Associations of Skeletal Muscle Mass and Fat Mass With Incident Cardiovascular Disease and All-Cause Mortality: A Prospective Cohort Study of UK Biobank Participants. J Am Heart Assoc 2021; 10: e019337.

45. Jung M, Raghu VK, Reisert M, et al. Deep learning-based body composition analysis from whole-body magnetic resonance imaging to predict all-cause mortality in a large western population. EBioMedicine 2024; 110: 105467.

46. Edin C, Ekstedt M, Scheffel T, et al. Ectopic fat is associated with cardiac remodeling-A comprehensive assessment of regional fat depots in type 2 diabetes using multi-parametric MRI. Front Cardiovasc Med 2022; 9: 813427.

47. Damluji AA, Alfaraidhy M, AlHajri N, et al. Sarcopenia and Cardiovascular Diseases. Circulation 2023; 147: 1534–1553.

48. Wang M, Hu S, Zhang F, et al. Correlation between sarcopenia and left ventricular myocardial mass in chronic heart failure patients. Aging Med (Milton) 2020; 3: 138–141.

49. Keng BMH, Gao F, Teo LLY, et al. Associations between Skeletal Muscle and Myocardium in Aging: A Syndrome of “Cardio-Sarcopenia”? J Am Geriatr Soc 2019; 67: 2568–2573.

50. Lian L-Y, Xia T, Chen Z-W, et al. Liver-Pancreas Fat Deposition: Impact on Cardiometabolic Multimorbidity and Cardiac Dysfunction. Liver Int 2026; 46: e70548.

51. Wang X, Yang Y, Han S, et al. Sex-specific associations of intrapancreatic fat deposition with incident type 2 diabetes. Commun Med (Lond) 2025; 5: 501.

52. Zhang Y, Liu Y and Petrov MS. Relationship of fat in the pancreas with cardiovascular disease: A systematic review and meta-analysis. Obes Rev 2025; 26: e13914.

53. Foster MC, Hwang S-J, Porter SA, et al. Fatty kidney, hypertension, and chronic kidney disease: the Framingham Heart Study. Hypertension 2011; 58: 784–790.

54. Xu W, Mesa-Eguiagaray I, Morris DM, et al. Clinical implications of bone marrow adiposity identified by phenome-wide association and Mendelian randomization in the UK Biobank. Nat Commun 2025; 16: 8332.

55. Li Z and Rosen CJ. The Multifaceted Roles of Bone Marrow Adipocytes in Bone and Hematopoietic Homeostasis. J Clin Endocrinol Metab 2023; 108: e1465–e1472.

56. Santopaolo M, Gu Y, Spinetti G, et al. Bone marrow fat: friend or foe in people with diabetes mellitus? Clin Sci (Lond) 2020; 134: 1031–1048.

57. Santopaolo M, Sambataro M, Spinetti G, et al. Bone marrow as a target and accomplice of vascular complications in diabetes. Diabetes Metab Res Rev 2020; 36 Suppl 1: e3240.

