## Supplementary Material for "Sex-specific association of body composition with left ventricular geometry and function parameters beyond body mass index: Results from the NAKO-MRI study"

### Supplementary text

#### Adipose tissue quantification

There are two distinct methods for the quantification of the adipose tissue (AT) compartments. First, compartments of macroscopic AT are quantified by the number segmented voxels multiplied with corresponding voxel dimensions (visceral and subcutaneous adipose tissue, inter-muscular adipose tissue). These values are reported in liters. Second, compartments of infiltrated fat into lean tissue are quantified by the ratio of the MR-acquired fat signal and the sum of the fat and water signal from the two-point Dixon MRI (SMFF, BMFF, pancreas FF). For hepatic fat, multi-echo Dixon MRI was used, allowing for the quantification of proton density fat fraction as opposed to the signal fat fraction available from two-point Dixon MRI.

VAT and SAT were segmented in axial orientation using a 3D U-Net model[1] (nnU-Net, full-resolution configuration) with fat- and water-selective images of the body trunk. VAT was defined as adipose tissue inside the abdominal cavity from the middle of the femoral heads to the cardiac apex and measured in liters[2]. SAT was defined as adipose tissue from the middle of the femoral heads to the middle of the humeral heads and measured in liters[2]. Hepatic fat was automatically quantified with a nnU-Net–based deep learning model and defined as proton density fat fraction in percentage using multi-echo Dixon MRI[3]. Skeletal muscle fat fraction (SMFF) and IMAT were obtained using an automated deep learning framework that quantifies volumetric and single-slice area body composition at the height of each thoracic and lumbar vertebra. For SMFF, skeletal muscle volumes were first quantified at all trunk, pelvic and proximal thigh muscles within the deep peripheral fascia from the upper plate of the first thoracic vertebra to the femoral insertion of the adductor brevis muscle. SMFF in percentage was then derived by dividing the mean intensity fat image by the sum of mean intensity fat and water image, thereby encompassing visible and non-visible fat[4]. In comparison, IMAT was measured as visible adipose tissue within and between the autochthonous spinal muscle and is given in liter[5]. Pancreas fat was measured using an automated deep learning pipeline, which quantifies 3D pancreas volume and fat in percentage[6]. Renal sinus fat was segmented in a transversal view using a hierarchical, multiscale 3D convolutional neural network (CNN) framework[7]. Renal sinus fat was measured in both kidneys as fat fraction in percentage and the average was calculated. Bone marrow fat fraction (BMFF) was derived from segmentations of individual vertebral bodies of the lumbar spine[8].

### Supplementary Figures

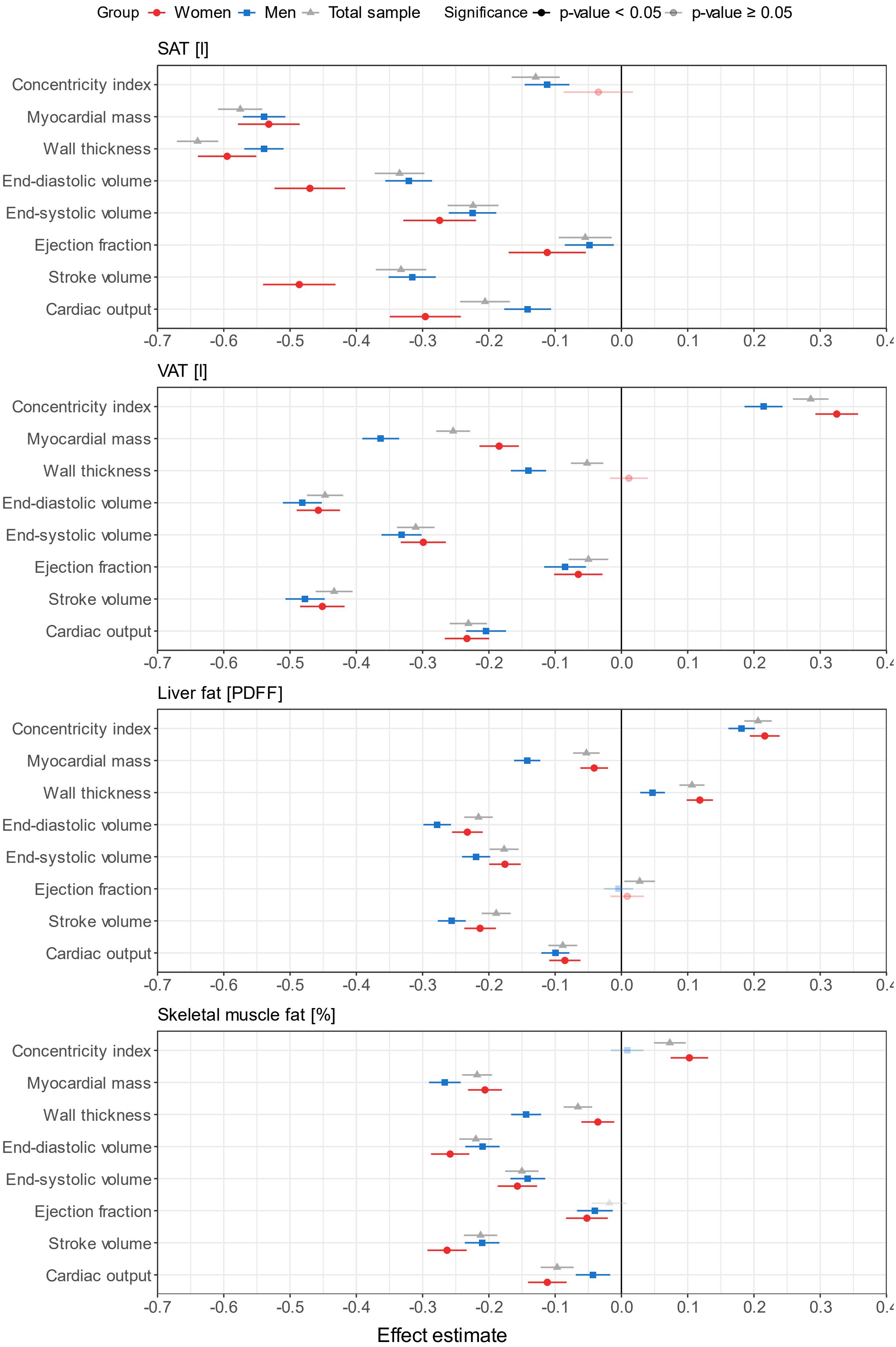


**Supplementary Figure 1** Associations from the base model of main adipose tissue exposures with cardiac geometry and function. Effect estimates for women are shown in red, for men in blue and for the total sample in gray. Models for the total sample were additionally adjusted for sex. Significant associations are shown in bold.

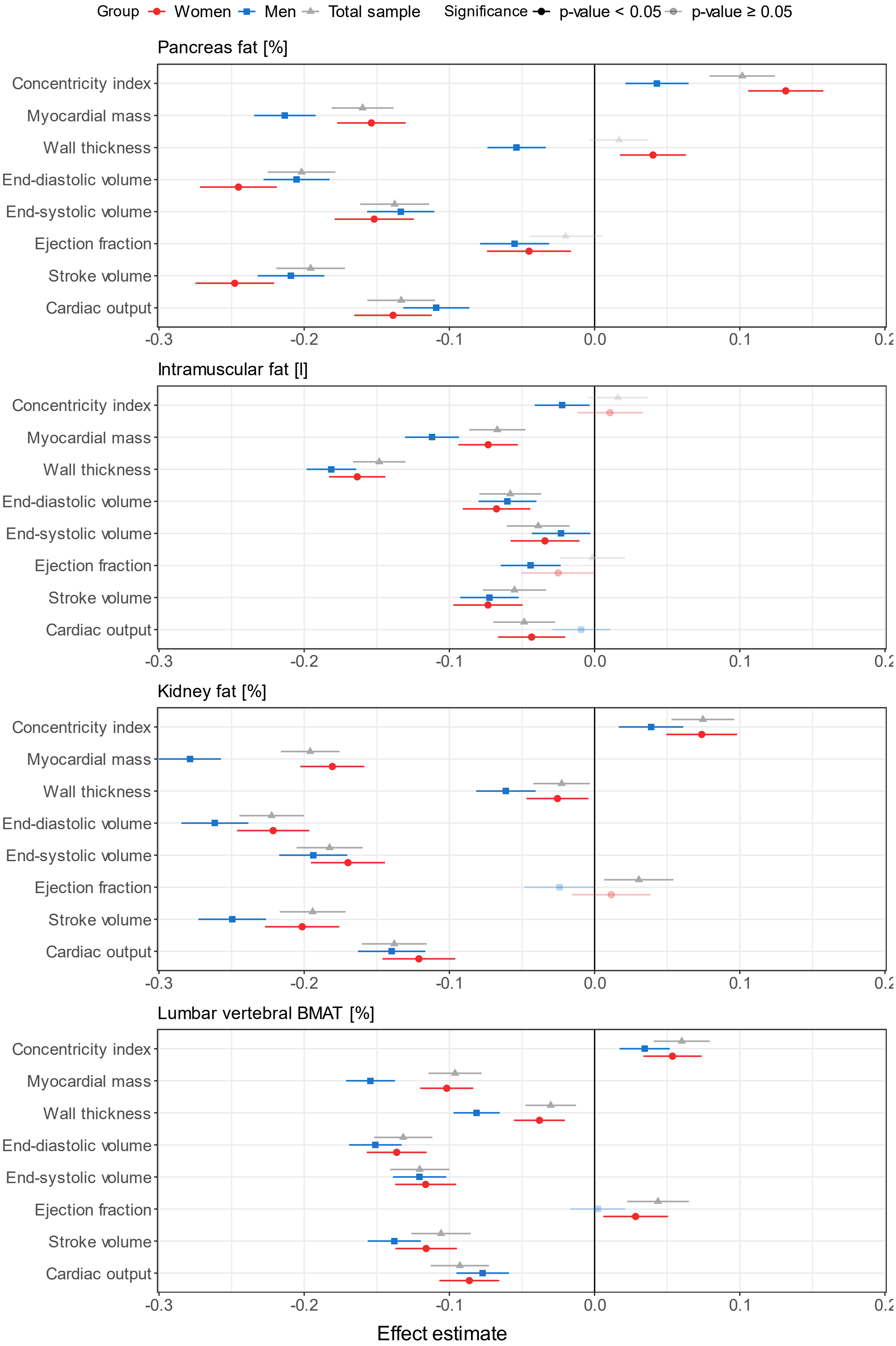


**Supplementary Figure 2** Associations from the base model of additional adipose tissue exposures with cardiac geometry and function. Effect estimates for women are shown in red, for men in blue and for the total sample in gray. Models for the total sample were additionally adjusted for sex. Significant associations are shown in bold.

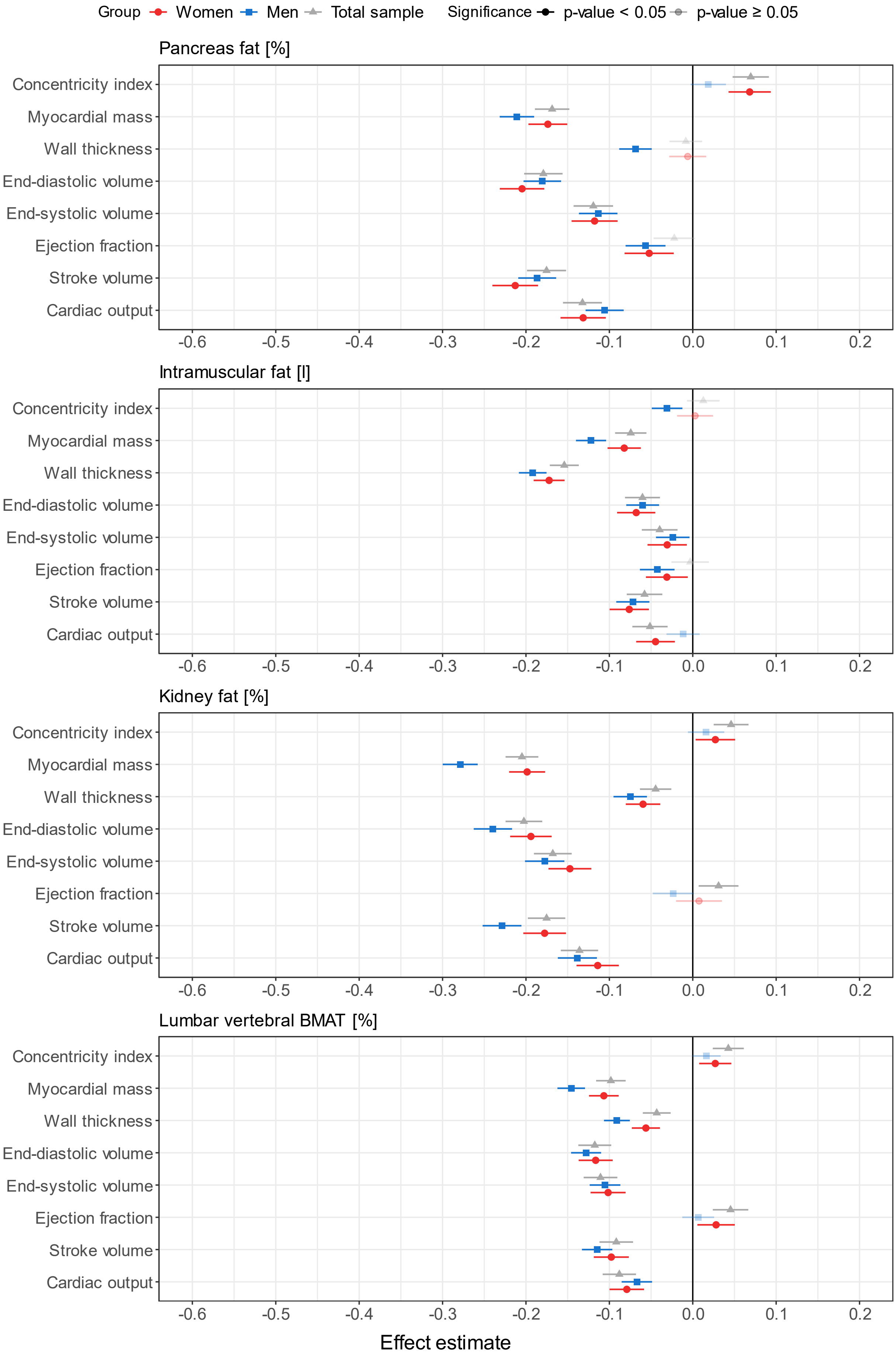


**Supplementary Figure 3** Associations from the full model of additional adipose tissue exposures with cardiac geometry and function. Effect estimates for women are shown in red, for men in blue and for the total sample in gray. Models for the total sample were additionally adjusted for sex. Significant associations are shown in bold.

### References


1. Isensee F, Jaeger PF, Kohl SAA, et al. nnU-Net: a self-configuring method for deep learning-based biomedical image segmentation. *Nat Methods* 2021; 18: 203–211.
2. Haueise T, Schick F, Stefan N, et al. Analysis of volume and topography of adipose tissue in the trunk: Results of MRI of 11,141 participants in the German National Cohort. *Sci Adv* 2023; 9: eadd0433.
3. Itter M-Nv, Grune E, Nonnenmacher T, et al. Prevalence and Characteristics of Steatotic Liver Disease in Germany - Magnetic Resonance Imaging in the German National Cohort (NAKO). *medRxiv* 2026: 2026.05.29.26354407.
4. Jung M, Raghu VK, Reisert M, et al. Deep learning-based body composition analysis from whole-body magnetic resonance imaging to predict all-cause mortality in a large western population. *EBioMedicine* 2024; 110: 105467.
5. Jung M, Rieder H, Reisert M, et al. Association between myosteatosis and impaired glucose metabolism: A deep learning whole-body magnetic resonance imaging population phenotyping approach. *J Cachexia Sarcopenia Muscle* 2024; 15: 1750–1760.
6. Jung M, Berkarda Z, Reisert M, et al. Refining cardiometabolic risk assessment using MRI-derived pancreas volume and fat content: insights from the NAKO and UK Biobank. *medRxiv* 2026.
7. Kellner E, Sekula P, Lipovsek J, et al. Imaging Markers Derived From MRI-Based Automated Kidney Segmentation—an Analysis of Data From the German National Cohort (NAKO Gesundheitsstudie). *Dtsch Arztebl Int* 2024; 121: 284–290.
8. Haueise T, Stefan N, Schulz TJ, et al. Automated shape-independent assessment of the spatial distribution of proton density fat fraction in vertebral bone marrow. *Z Med Phys* 2024; 34: 436–445.
